# An expert-referenced synthetic benchmark of depression-related response scoring across 20 large language models (LLMs) using Reflect-10

**DOI:** 10.64898/2026.12.01.26369359

**Authors:** Ocean Hettiarachchi, Barry L. Bentley

## Abstract

Open-ended questionnaires allow people to describe depression-related experiences in their own words, but the ability of large language models (LLMs) to reproduce expert judgements of these responses requires evaluation. We benchmarked 20 general-purpose LLMs against expert-assigned depression-related ratings of synthetic open-ended answers elicited using Reflect-10, an experimental 10-item questionnaire based on the DSM-5-TR criteria.

Practising psychologists authored 50 synthetic personae comprising 500 nested answers and assigned response-level depression-likelihood ratings (0 to 1) and intensities for 28 emotions. LLMs scored the answers in a single zero-shot completion per model; a fine-tuned RoBERTa classifier provided emotion outputs only. Performance against expert ratings was assessed using correlations, error, receiver operating characteristic, Bland-Altman and band-level analyses. Correlation confidence intervals used persona-clustered bootstrapping.

LLM scores correlated strongly with expert ratings (Pearson r 0.883 to 0.905; AUC 0.964 to 0.980). Exact agreement across five rating bands was 58.2%, and within-one-band agreement was 92.1%, with predominantly upward disagreement for intermediate responses. Emotion-score associations were moderate and variable; RoBERTa exceeded LLM provider mean correlations for 11 of 28 emotions.

Strong association and discrimination coexisted with imperfect absolute agreement. Findings are limited to controlled synthetic conditions, a single zero-shot run per model and a limited expert reference. Sentiment–depression regressions were exploratory.

The synthetic benchmark and research pipeline support replication and extension, and further investigation of Reflect-10 as a candidate for preliminary screening. Independent real-respondent and psychometric validation are required before considering clinical applications.

**AUTHOR SUMMARY:** We explored whether artificial intelligence can help researchers screen early signs of depression. Most established screening questionnaires ask people to choose from fixed answers. Written responses offer a different way for people to describe their experiences, but automated interpretation needs careful testing before any use in healthcare.

We compared scores from 20 language models with ratings given by clinical psychologists to 500 answers written for 50 fictional personae, to a newly developed instrument called Reflect-10. We used fictional responses to avoid sharing sensitive personal information with commercial services. The models generally distinguished answers given higher depression-related ratings from those given lower ratings. However, they often disagreed with psychologists about the degree of concern, particularly when answers contained mixed signals. Their ability to recognise individual emotions was more variable.

We provide a shared set of fictional responses and research tools to support further comparisons. Our findings show why strong overall results do not necessarily mean that individual scores are reliable. Studies involving real respondents, independent clinical assessments and repeated testing are needed before considering healthcare applications.

## 1. INTRODUCTION

Depression is among the most prevalent mental health conditions worldwide, affecting an estimated 322 million people,[1] and is characterised by persistent low mood, loss of interest, and emotional and physical impairment.[2] Early treatment improves outcomes; however, established self-report instruments used for screening, such as the Patient Health Questionnaire-9 (PHQ-9) and Beck Depression Inventory (BDI-II), rely on closed-ended formats with fixed response options.[3-5] Although efficient and psychometrically validated, these formats compress complex emotional experience into predefined categories, and screening scores can overestimate prevalence relative to diagnostic interviews.[6]

Open-ended, free-text responses provide greater opportunities for data collection than fixed-option formats, allowing respondents to describe their experiences in their own words. Many people, particularly younger or socially isolated groups in whom early detection is most valuable, also prefer text-based communication, including for sensitive topics,[7-10] which motivates studying open-ended responses in digital health.

Large language models (LLMs) provide a means of studying automated interpretation of open-ended text in digital health. Earlier work applied machine-learning and multimodal pipelines to clinical interview corpora,[11, 12] and subsequent studies have examined transformer and GPT-based models for depression detection,[13-15] simulation of depressive symptomatology,[16] and conversational administration of existing instruments.[17] The present study addresses a narrower evaluation question: how closely do general-purpose LLM scores reproduce expert judgements of depression-related content in a controlled set of open-ended responses?

A parallel literature has used emotion-aware text analysis to detect depression markers, predominantly in social-media text.[18-21] Comparing fine-grained emotion outputs with professional response-level ratings provides a secondary benchmark question, distinct from assessing clinical depression risk.

We used Reflect-10, an experimental open-ended response-elicitation framework informed by the Diagnostic and Statistical Manual of Mental Disorders, Fifth Edition, Text Revision (DSM-5-TR) criteria, with 50 psychologist-authored synthetic personae comprising 500 answers. The contributions are: (1) an expert-referenced comparison of depression-related response scoring across 20 LLMs; (2) assessment of association, discrimination and absolute agreement as distinct performance dimensions; (3) a secondary comparison of emotion scoring with expert ratings and a specialist RoBERTa classifier; and (4) a synthetic benchmark and research pipeline for replication and extension, with availability described in the Data Availability statement. Relationships between sentiment and depression-related ratings were explored separately.

## 2. MATERIALS AND METHODS

### 2.1. Ethics statement

The study was reviewed and approved by the Research Ethics Committee of the Cardiff School of Technologies, Cardiff Metropolitan University (approval reference CST-UG-116). No human participants or real patient data were involved; all questionnaire responses analysed were synthetic personae authored by practising mental-health professionals. Synthetic data were used specifically to avoid transmitting sensitive personal information to third-party LLM providers, several of which reserve the right to retain submitted data for model training.

### 2.2. Study design

The study had four stages: (i) development of an experimental open-ended questionnaire (Reflect-10) informed by DSM-5-TR criteria; (ii) creation of synthetic respondent personae and response-level reference ratings by practising psychologists; (iii) automated collection of depression-related and emotion scores from 20 LLMs, and emotion outputs only from a fine-tuned transformer classifier (RoBERTa), through a purpose-built pipeline; and (iv) statistical comparison of model outputs against the reference standard. Abbreviations are listed in S1 Table.

### 2.3. The Reflect-10 questionnaire

Unlike established closed-ended screening instruments, Reflect-10 is an experimental 10-item, open-ended questionnaire developed to elicit free-text responses concerning selected DSM-5-TR features of major depressive disorder.[2] A diagnosis requires at least five symptoms over two weeks, including depressed mood or loss of interest.[22] Items were derived through a hybrid approach, adapting constructs from established closed-ended instruments (principally the BDI-II) into open-ended prompts. A draft was reviewed by practising psychologists and revised for clarity, relevance, and sensitivity. The full questionnaire and its mapping to DSM-5-TR criteria are provided in Table 1.

**Table 1.** The Reflect-10 open-ended depression scoring questionnaire and its relevant DSM-5-TR criteria.

| **Question** | **Relevant DSM-5-TR Criteria** |
|---|---|
| 1. Can you describe how your mood has been over the past two weeks? Have you been feeling down, irritated, annoyed, or like crying? | (A1) Depressed mood – reflecting persistent sadness or irritability, a key symptom |
| 2. How has your energy level been lately? Have there been times when you felt unusually tired, restless, or unable to do things you usually enjoy? | (A6) Fatigue or loss of energy; (A5) psychomotor agitation; (A2) diminished interest or pleasure |
| 3. How have you been sleeping recently? Have you been experiencing difficulty falling asleep, staying asleep, or waking up earlier than you’d like? | (A4) Insomnia or hypersomnia – assessing sleep disturbances that are common in depression |
| 4. Are there activities or hobbies you used to enjoy but no longer find interesting? If so, how long have you been feeling this way? | (A2) Anhedonia – diminished interest or pleasure in previously enjoyed activities |
| 5. Have you noticed any changes in your appetite or eating habits recently? If so, can you describe those changes and how long they’ve been occurring? | (A3) Appetite or weight changes – significant changes in appetite or weight |
| 6. How do you feel about yourself right now? Have there been times when you’ve felt disappointed, as though you deserve punishment, or that life feels meaningless? | (A7) Feelings of worthlessness or excessive/inappropriate guilt – reflecting negative self-perception and self-blame |
| 7. Have you found it harder to concentrate or make decisions lately? Can you provide an example? | (A8) Diminished ability to think or concentrate, indecisiveness – a cognitive symptom frequently observed in depression |
| 8. How have your interactions with friends, family, or colleagues been recently? Have you felt more withdrawn or isolated than usual? If so, since when? | (A2) Diminished interest or pleasure in social activities – an extension of anhedonia, with a focus on social withdrawal |
| 9. Have you experienced any feelings of hopelessness, disgust, guilt, or a sense that things won’t get better? Do you feel it’s your fault and blame yourself? | (A7) Excessive or inappropriate guilt; (A1) depressed mood, including hopelessness |
| 10. Have you been experiencing any headaches, body aches, digestive issues, or changes in weight or appearance? Can you describe how they affect you? | (A3/A5) Somatic symptoms – physical manifestations such as changes in weight or bodily aches |

### 2.4. Depression-likelihood scoring system

Each of the 500 answers was assigned a depression-likelihood score by a practising psychologist, from 0 (least likely to show early signs of depression) to 1 (most likely), in increments of 0.1, divided into five descriptive bands (Table 2): Very Low (0 to 0.2), Low (0.2 to 0.4), Moderate (0.4 to 0.6), High (0.6 to 0.8), and Very High (0.8 to 1.0). Table 2 specifies the band boundaries. The term ‘depression-likelihood score’ describes the original rating task: these are task-specific judgements of individual answers. The same scale and bands were applied to expert and LLM ratings for comparison.

**Table 2.**
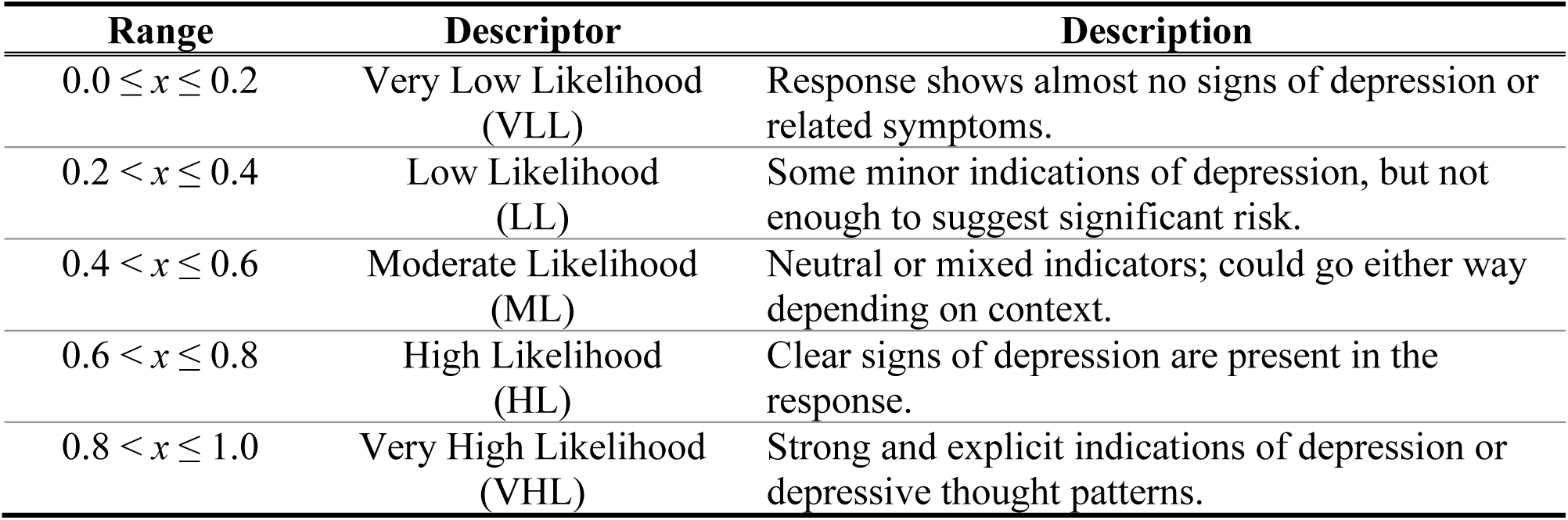
The depression-likelihood rating rubric used for Reflect-10 answers.

| **Range** | **Descriptor** | **Description** |
|---|---|---|
| 0.0 ≤ *x* ≤ 0.2 | Very Low Likelihood<br>(VLL) | Response shows almost no signs of depression or related symptoms. |
| 0.2 < *x* ≤ 0.4 | Low Likelihood<br>(LL) | Some minor indications of depression, but not enough to suggest significant risk. |
| 0.4 < *x* ≤ 0.6 | Moderate Likelihood<br>(ML) | Neutral or mixed indicators; could go either way depending on context. |
| 0.6 < *x* ≤ 0.8 | High Likelihood<br>(HL) | Clear signs of depression are present in the response. |
| 0.8 < *x* ≤ 1.0 | Very High Likelihood<br>(VHL) | Strong and explicit indications of depression or depressive thought patterns. |

### 2.5. Sentiment scoring system

In parallel, to account for multiple contextual emotions with varying intensities, each response was rated for the intensity of 28 predefined emotions (e.g., sadness, annoyance, nervousness) on a 0 to 1 scale, matching the label set of the GoEmotions taxonomy (full list in S3 Table). Multi-label scoring was used to capture the co-occurrence of several emotions of varying intensity within a single response. Worked examples of expert scores are given in S4 Table.

### 2.6. Persona creation

Fifty synthetic personae were authored by practising psychologists, each comprising a complete set of answers to Reflect-10 (500 nested answers in total), with expert depression-related and sentiment ratings for individual answers. Personae were designed to span a range of presentations and to represent how a hypothetical patient may respond, drawing on clinical experience: some expressed clear early or established depressive symptoms, whereas others were unlikely to indicate depression. Response style and length varied from brief to detailed. Contributing psychologists were chosen with experience practising in different countries to reflect cross-cultural variation in emotional expression, with experience of patients in the United Kingdom, Australia, New Zealand and Sri Lanka. Personae were shuffled before distribution to psychologists for scoring, to mitigate individual rater bias. The full persona set is provided in S2 Table.

### 2.7. Large language model (LLM) evaluation

A total of 20 LLMs were evaluated, spanning proprietary providers (OpenAI, Google, Anthropic) and open-weight providers (DeepSeek, Meta, Alibaba); the full model list with version identifiers is given in S7 Table. Each model provided its own depression-likelihood and emotion scores within a zero-shot setting. Data were collected between October 2024 and January 2026, yielding 318,500 data cells, including the sentiment scores provided by the RoBERTa model (S6 Table).

### 2.8. Data collection and research pipeline

Data were collected with a purpose-built, openly released, research pipeline (see Data Availability) comprising separate data-acquisition and analysis components (see Figure 1). Persona answers were submitted to each LLM via OpenRouter (a unified LLM API platform) with instructions to return depression-likelihood and 28-emotion sentiment scores in JSON. Malformed outputs were re-parsed into valid JSON before storage. The same answers were scored by the fine-tuned RoBERTa model ‘SamLowe/roberta-base-go_emotions’[23] for the 28 emotions. All outputs were stored per model. The prompts used are given in S1 Appendix. Each score was obtained from a single, zero-shot completion.

**Figure 1.**
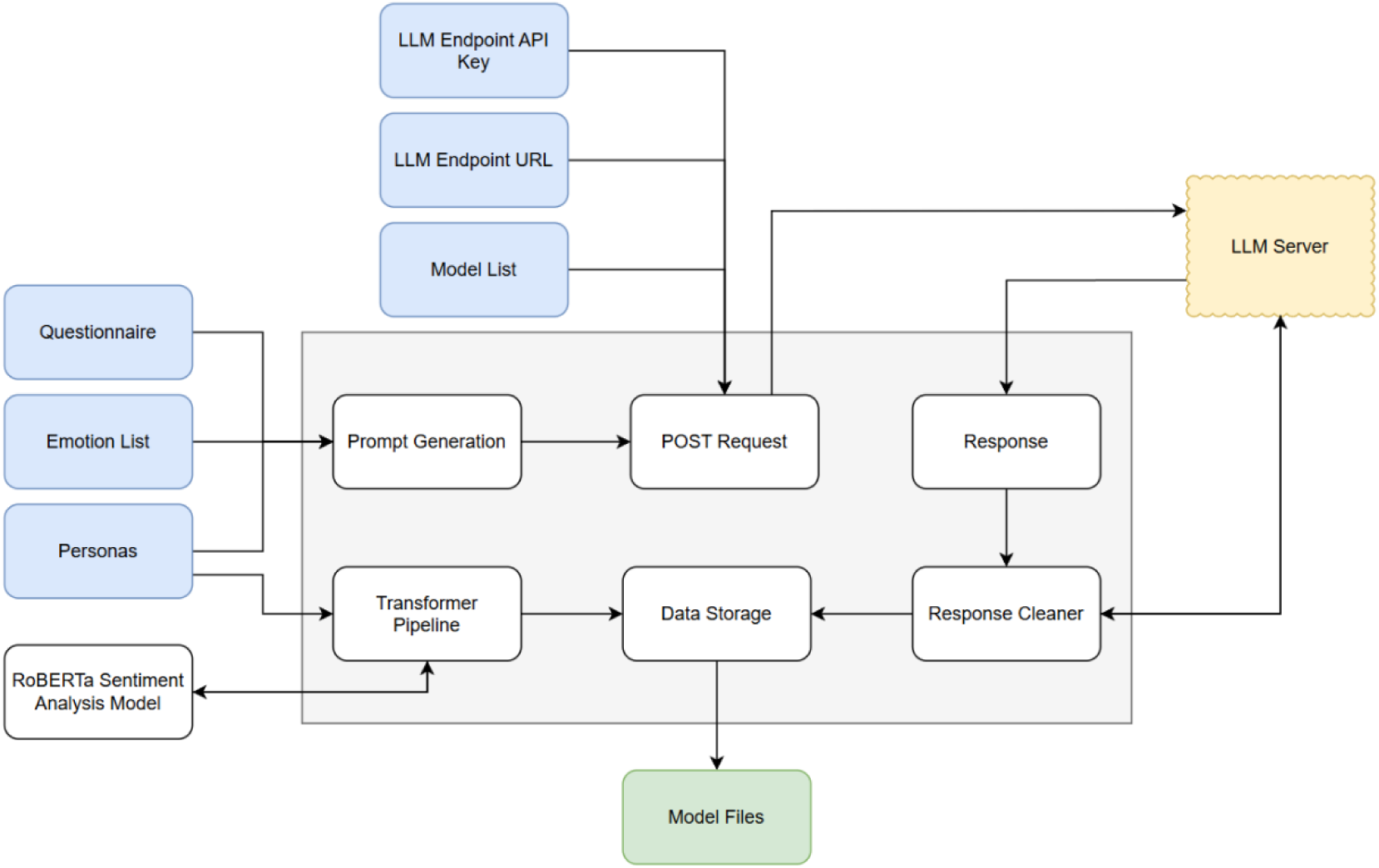
High-level architecture of the data-acquisition component of the research pipeline. *Alt text:* Flow diagram of the data-acquisition pipeline.

### 2.9. Statistical analysis

Agreement between model and expert depression-likelihood scores was assessed using Pearson (*r*) and Spearman (*ρ*) correlation coefficients, root mean squared error (RMSE), and mean absolute error (MAE). Two-sided 95% confidence intervals for the correlations were estimated using a bias-corrected and accelerated (BCa) cluster bootstrap with 10,000 resamples, resampling the 50 personae with replacement and retaining all ten answers and their paired scores within each persona; intervals were pointwise and were not adjusted for multiple comparisons. Discriminative ability was assessed using receiver operating characteristic (ROC) curves and the area under the curve (AUC), dichotomising expert scores at 0.5, with sensitivity analyses at 0.4 and 0.6. Agreement was further characterised using mean ± SD plots, Bland-Altman analysis (mean bias and 95% limits of agreement), and graded confusion matrices over the five likelihood bands. For sentiment, per-emotion Pearson correlations between each model and the experts were computed for all 28 emotions. The relationship between sentiment and depression was examined using Pearson correlations, ordinary least squares (OLS) multiple regression, and LASSO regression. Analyses used Python with pandas, NumPy, SciPy, scikit-learn, and statsmodels; package versions are listed in S1 Appendix.

Bonferroni correction was applied separately to four families of tests: 40 depression-score correlations (Pearson and Spearman correlations for each of 20 models), 556 model-expert per-emotion correlations, 28 expert-rated depression-sentiment correlations, and 28 OLS predictor coefficients (excluding the intercept). Comparisons omitted owing to near-zero variance were excluded from the correction. Statistical significance was assessed at an adjusted *α* = 0.05.

## 3. RESULTS

### 3.1. Agreement with expert depression-related response ratings

#### 3.1.1. Performance metrics

Performance against expert reference ratings was assessed across all 500 answers (Table 3). Correlations were uniformly strong: the mean Pearson r across the 20 models was 0.893 (*SD* = 0.005; range 0.883 to 0.905) and the mean Spearman ρ was 0.767 (*SD* = 0.009; range 0.749 to 0.781). Mean RMSE was 0.171 and mean MAE was 0.116; all correlations remained significant after Bonferroni correction (adjusted p < 0.001). GPT-4o had the lowest MAE and joint-lowest RMSE at the reported precision, whereas Llama 3.3 70B had the highest Pearson correlation but also the highest MAE. Pointwise 95% confidence intervals overlapped substantially across models; for Pearson r they were 0.803 to 0.939 for GPT-4o and 0.808 to 0.941 for Llama 3.3 70B.

**Table 3.** Depression-related response-score performance against expert ratings across 500 nested answers from 50 personae. All Pearson and Spearman correlation tests yielded Bonferroni-adjusted *p* < 0.001 (40 tests). AUCs use expert scores ≥0.5 as the positive class. Green/bold indicate the most favourable values, and red/underlined indicate the least favourable values within each column, at three-decimal precision, including ties.

| **Model** | **Pearson** *r* | **Spearman *ρ*** | **RMSE** | **MAE** | **AUC** |
|---|---|---|---|---|---|
| Claude 3.5 Haiku | 0.897 | 0.773 | **0.165** | 0.119 | **0.980** |
| Claude 3.5 Sonnet | 0.894 | 0.762 | 0.173 | 0.123 | 0.974 |
| Claude 3.7 Sonnet | 0.893 | 0.766 | 0.172 | 0.118 | 0.974 |
| Claude 3.7 Sonnet Thinking | 0.892 | 0.771 | 0.170 | 0.110 | 0.972 |
| DeepSeek R1 | 0.893 | 0.763 | 0.167 | 0.111 | 0.972 |
| DeepSeek V3 | 0.893 | 0.770 | 0.170 | 0.121 | 0.975 |
| DeepSeek V3 0324 | 0.895 | 0.772 | 0.167 | 0.115 | 0.973 |
| Gemini 2.0 Flash | 0.890 | 0.753 | 0.169 | 0.115 | 0.969 |
| Gemini 2.0 Flash Lite | 0.892 | 0.764 | 0.169 | 0.116 | 0.972 |
| Gemini 2.0 Flash Thinking | 0.891 | **0.781** | 0.168 | 0.118 | 0.975 |
| Gemini 2.5 Pro | 0.892 | 0.758 | 0.174 | 0.110 | 0.974 |
| GPT-4o | 0.901 | 0.775 | **0.165** | **0.105** | 0.971 |
| GPT-4o Mini | 0.886 | 0.766 | 0.175 | 0.113 | 0.968 |
| Llama 3.1 405B | 0.898 | 0.780 | 0.171 | 0.111 | 0.972 |
| Llama 3.2 3B | 0.894 | 0.778 | 0.185 | 0.109 | 0.964 |
| Llama 3.3 70B | **0.905** | 0.777 | 0.178 | 0.124 | 0.976 |
| o1 Mini | 0.883 | 0.754 | 0.172 | 0.123 | 0.973 |
| o3 Mini | 0.886 | 0.749 | 0.170 | 0.119 | 0.968 |
| Qwen 2.5 72B | 0.893 | 0.771 | 0.166 | 0.117 | 0.968 |
| Qwen QwQ 32B | 0.898 | 0.755 | 0.173 | 0.114 | 0.974 |

#### 3.1.2. Proprietary versus open-weight models

Grouping models by access type (Figure 2), open-weight models (DeepSeek, Meta, Alibaba; *n* = 8) had mean Pearson *r* = 0.896 (*SD* = 0.004), compared with 0.891 (*SD* = 0.005) for proprietary models (OpenAI, Google, Anthropic; *n* = 12). Llama 3.3 70B, an open-weight model, had the highest individual Pearson correlation (*r* = 0.905), but not the most favourable result on every criterion. The smallest model tested (Llama 3.2 3B, 3B parameters) reached *r* = 0.894, although it had the highest RMSE (0.185) and lowest AUC (0.964).

**Figure 2.**
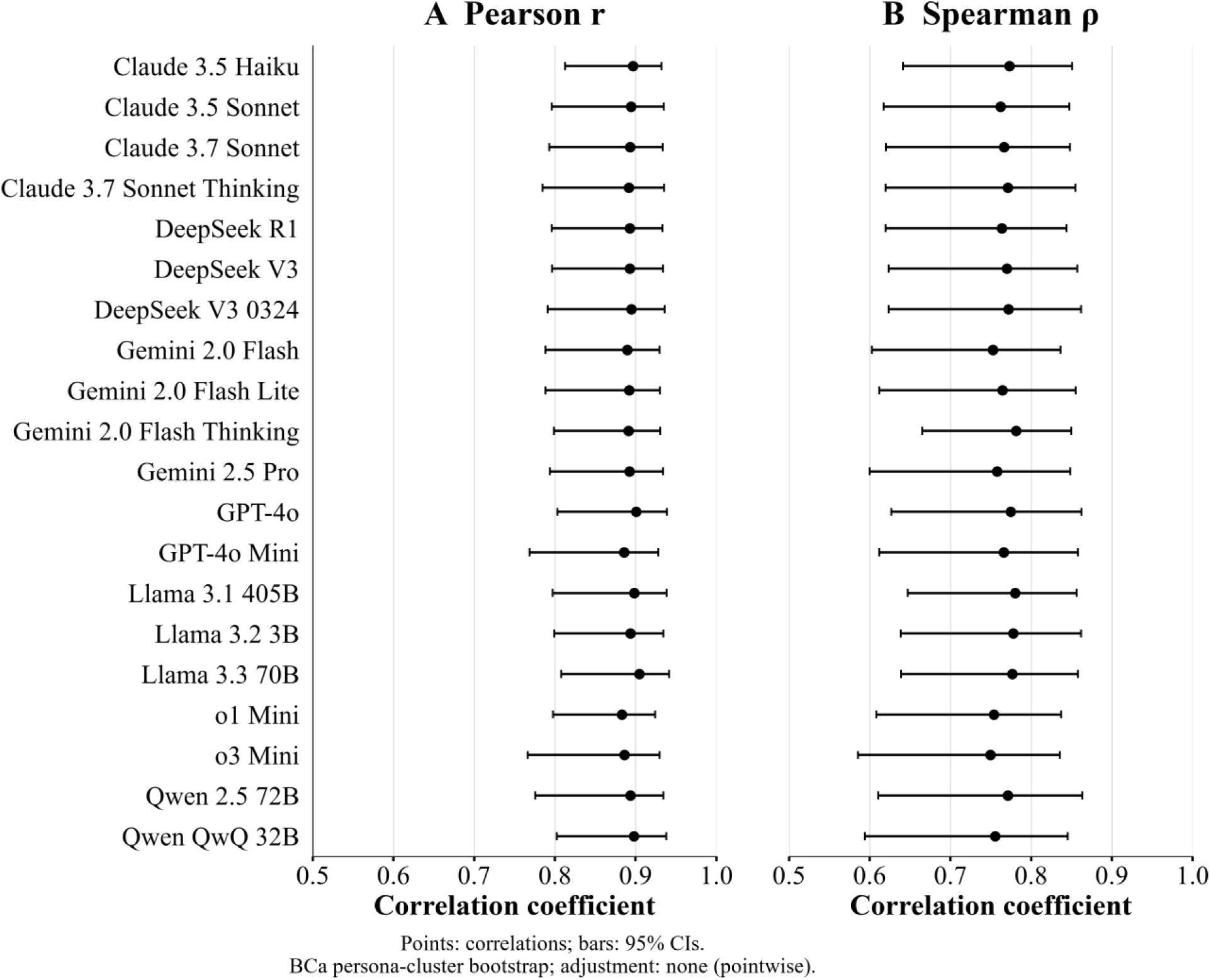
Forest plot of associations between LLM and expert depression-related response ratings for the synthetic Reflect-10 benchmark (showing persona-clustered bootstrap 95% CIs). Panel A shows Pearson r and panel B shows Spearman ρ. *Alt text:* Two-panel forest plot listing the 20 LLMs on the vertical axis.

#### 3.1.3. Distributional comparison

Across the six providers, individual-model medians of the depression score ranged from 0.700 to 0.800, compared with an expert median of 0.600 (box plots in S1 Fig). Provider-level medians were 0.700 for Google, Anthropic, DeepSeek, Alibaba and OpenAI, and 0.800 for Meta. These comparisons were descriptive and were not formally tested.

#### 3.1.4. Discriminative ability

Discrimination between higher expert-rated responses (expert score ≥ 0.5) and lower expert-rated responses (expert score < 0.5) was strong for all models (Figure 3), with provider median AUCs from 0.970 (OpenAI) to 0.974 (Anthropic). Across individual models, AUCs ranged from 0.964 to 0.980 at the 0.5 threshold, from 0.968 to 0.983 at 0.4, and from 0.926 to 0.949 at 0.6 (S1 Fig).

**Figure 3.**
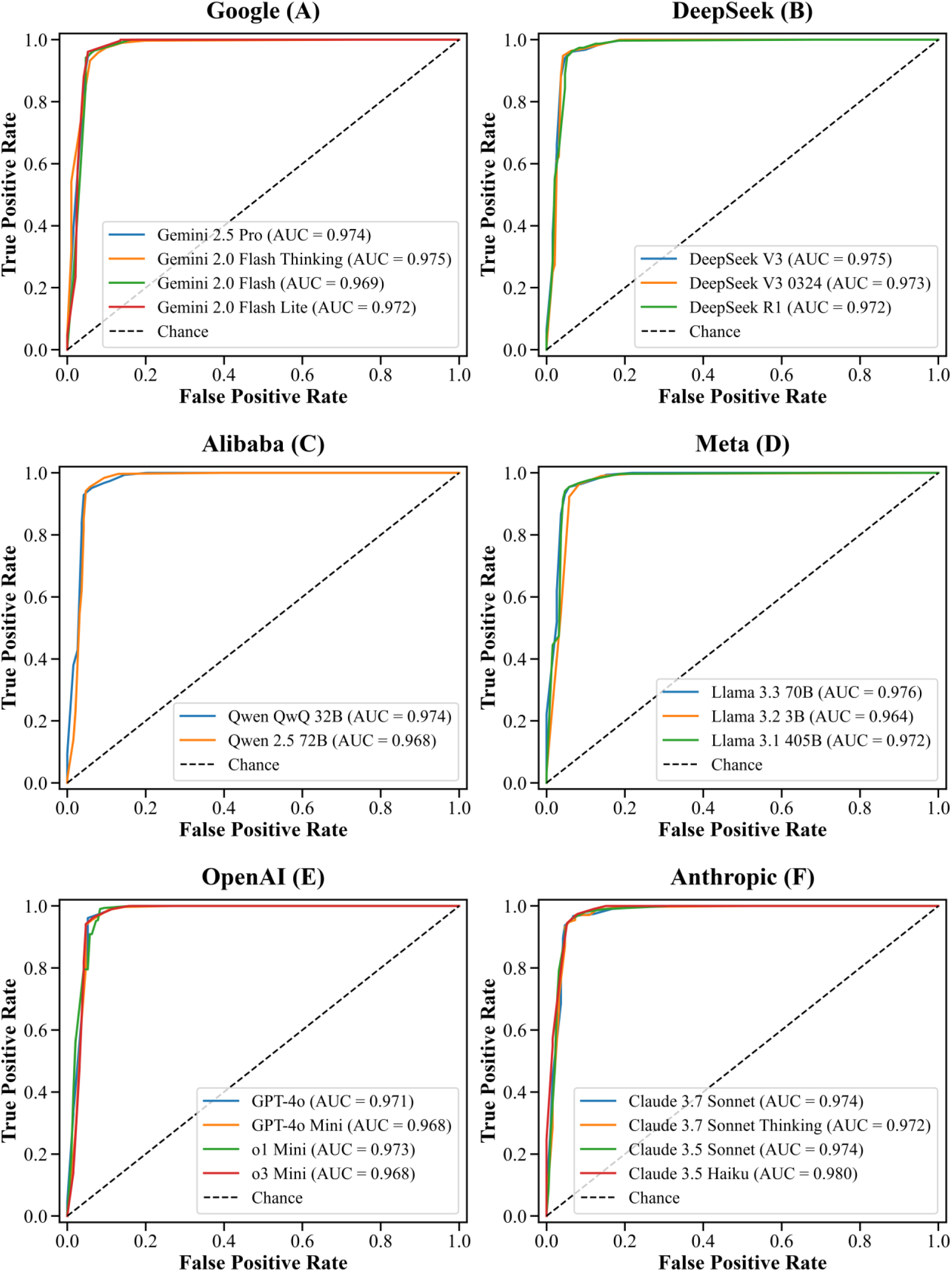
ROC curves for the 20 LLMs discriminating expert-defined response categories (expert scores dichotomised at 0.5). Panels show (A) Google, (B) DeepSeek, (C) Alibaba, (D) Meta, (E) OpenAI and (F) Anthropic models. *Alt text:* Six receiver operating characteristic panels, one per provider.

#### 3.1.5. Pointwise agreement

Mean ± SD plots (S2 Fig) showed that model means broadly tracked expert scores, with two departures from the line of perfect agreement: several curves sat above it in the mid-range (expert approximately 0.4 to 0.6), and at the high end (expert approximately 0.8 to 0.9) they flattened at approximately 0.75 to 0.82 rather than approaching 0.9.

Bland-Altman analyses (Figure 4) were conducted to quantify mean bias and 95% limits of agreement (LOA). The model with the highest Pearson correlation to expert assessment (Llama 3.3 70B; r = 0.905) showed a mean difference of +0.082 (95% LOA −0.229 to +0.393), whereas the model with the lowest Pearson correlation (o1 Mini; r = 0.883) showed a near-zero mean difference of −0.0002 (95% LOA −0.337 to +0.337). Across all 20 models, mean bias ranged from −0.004 to +0.082 (S1 Fig).

**Figure 4.**
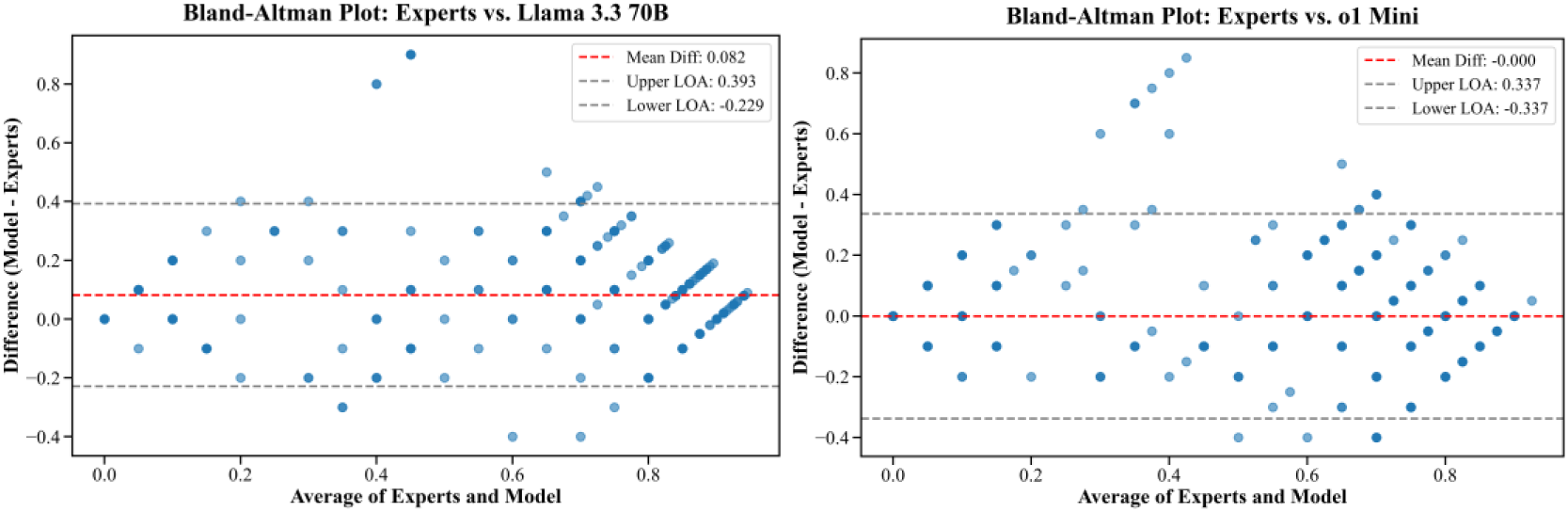
Bland-Altman plots comparing LLM and expert depression-related response ratings in the synthetic Reflect-10 benchmark: Llama 3.3 70B (left) and o1 Mini (right). *Alt text:* Two Bland-Altman scatter plots of model minus expert depression score against the average of the two.

#### 3.1.6. Categorical agreement

Categorical agreement between LLM and expert assessments was examined using graded confusion matrices (Figure 5), with scores assigned to the five likelihood bands defined in Table 2. Exact band agreement was strongest in the VLL category and weakest in the ML category.

**Figure 5.**
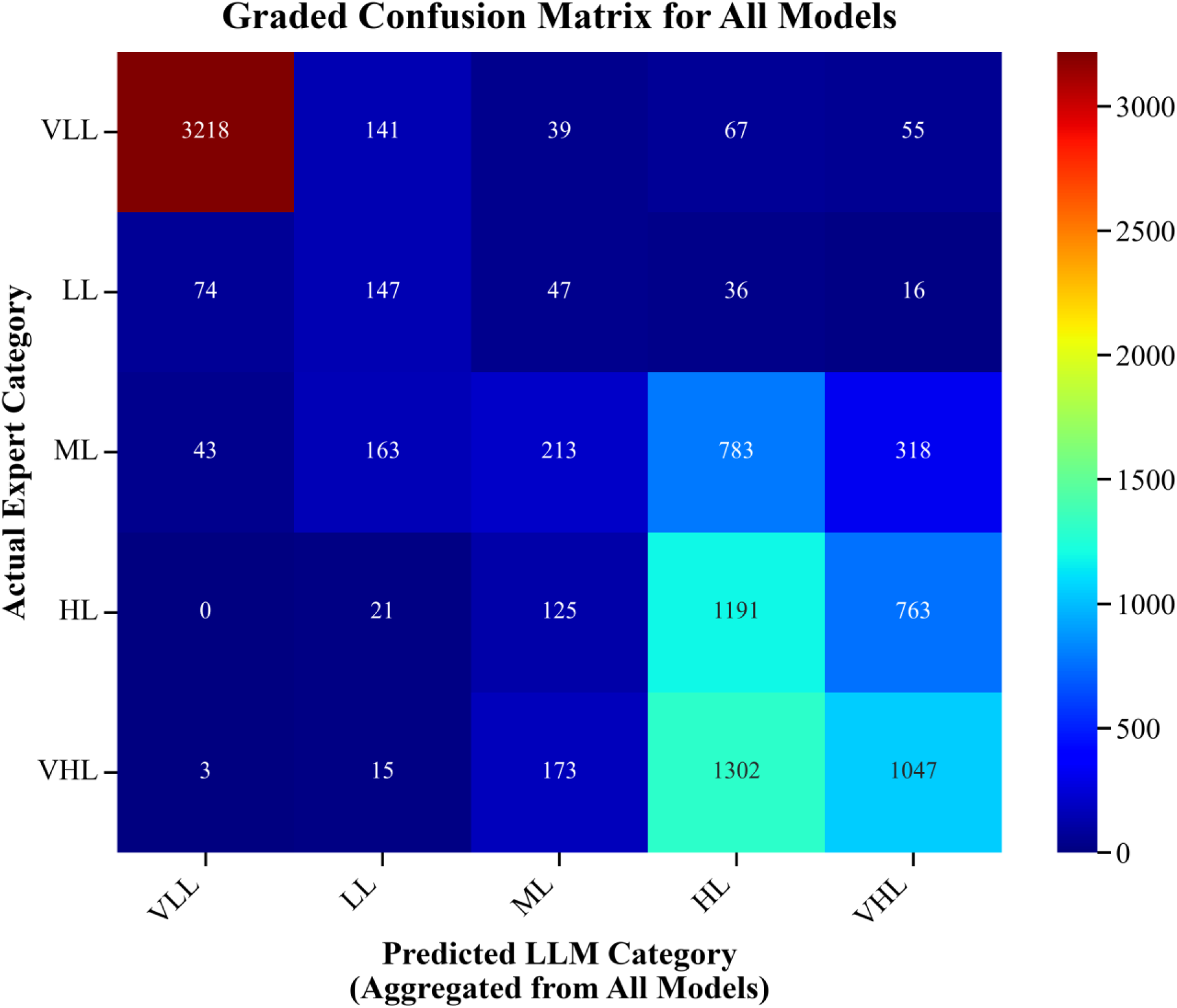
Graded confusion matrix aggregating response-level assessments from 20 LLMs against expert ratings for synthetic Reflect-10 answers across five task-specific depression-likelihood bands. *Alt text:* Five-by-five heatmap of counts, with the expert category in rows and the LLM category in columns for the very low, low, moderate, high and very high likelihood bands.

Strong VLL agreement was observed across all six providers: across all models, 91.42% of assessments of expert-rated VLL responses remained in the same category. For expert-rated ML responses, 14.01% of model assessments remained in ML, while 72.43% were assigned to higher bands (HL or VHL) and 13.55% to lower bands (VLL or LL), indicating predominantly upward disagreement. Averaged across all 20 models, exact-band agreement was 58.16% and within-one-band agreement, defined as assignment to the same or an adjacent band, was 92.14%. Individual-model comparisons are provided in S1 Fig.

### 3.2. Secondary comparison of emotion scoring with expert ratings

#### 3.2.1. Performance metrics

Per-emotion Pearson correlations between each LLM and the experts were computed for all 28 emotions (Table 4; individual-model results in S5 Table). In contrast to depression-related scoring, emotion-score associations varied substantially by emotion. Across the 20 LLMs, mean correlations were 0.458 for sadness, 0.512 for disappointment and 0.476 for neutral, all significant after Bonferroni correction (adjusted p < 0.001), whereas no LLM correlation for caring or surprise remained significant. Thirty-two LLM-emotion correlations could not be computed because variance was near zero (disapproval, realisation, admiration, curiosity, surprise and amusement). Of the 556 valid tests including RoBERTa, 332 remained significant at Bonferroni-adjusted *p* < 0.05. Averaged within provider and then across emotions, Google had the highest provider mean (*r* = 0.256), numerically close to RoBERTa (0.254). Llama 3.2 3B produced the lowest computable correlation for 17 of the 28 emotions, which may reflect its small size.

**Table 4.** Mean per-emotion Pearson correlations between LLM provider scores and expert ratings, with RoBERTa included as a benchmark. Provider results are arithmetic means across available models. Green/bold and red/underlined indicate the highest and lowest computable coefficients, respectively, among the displayed methods. Rankings were based on unrounded values. NC indicates that no correlation was computable since all models from that provider exhibited near-zero variance for the emotion.

| **Emotion** | **RoBERTa** | **Google** | **DeepSeek** | **Alibaba** | **Meta** | **OpenAI** | **Anthropic** |
|---|---|---|---|---|---|---|---|
| sadness | 0.457 | **0.480** | 0.471 | 0.448 | 0.417 | 0.459 | 0.462 |
| disappointment | 0.509 | 0.555 | 0.491 | 0.439 | 0.514 | 0.440 | **0.594** |
| neutral | 0.246 | 0.474 | 0.471 | 0.484 | 0.428 | 0.488 | **0.500** |
| annoyance | **0.247** | 0.182 | 0.140 | 0.175 | 0.124 | 0.143 | 0.176 |
| disapproval | −0.033 | 0.052 | −0.023 | **0.165** | 0.073 | −0.013 | 0.051 |
| realization | **0.203** | 0.040 | 0.013 | 0.031 | −0.006 | 0.033 | 0.058 |
| nervousness | **0.614** | 0.565 | 0.513 | 0.454 | 0.363 | 0.489 | 0.576 |
| grief | **0.327** | 0.276 | 0.315 | 0.261 | 0.267 | 0.279 | 0.269 |
| approval | **0.339** | 0.208 | 0.172 | 0.263 | 0.021 | 0.144 | 0.148 |
| remorse | 0.442 | **0.472** | 0.359 | 0.346 | 0.307 | 0.417 | 0.469 |
| optimism | 0.202 | 0.364 | 0.340 | **0.366** | 0.321 | 0.344 | 0.364 |
| caring | **0.110** | −0.018 | −0.035 | 0.042 | 0.014 | −0.024 | −0.027 |
| admiration | **0.305** | −0.008 | 0.074 | −0.052 | 0.004 | −0.014 | 0.079 |
| love | 0.149 | 0.225 | 0.193 | 0.132 | 0.189 | 0.222 | **0.251** |
| anger | 0.272 | 0.282 | 0.273 | **0.342** | 0.158 | 0.236 | 0.281 |
| desire | 0.028 | **0.152** | 0.013 | 0.030 | 0.044 | 0.108 | 0.075 |
| joy | 0.422 | 0.503 | 0.513 | 0.522 | 0.366 | 0.483 | **0.532** |
| confusion | **0.332** | 0.302 | 0.253 | 0.261 | 0.133 | 0.231 | 0.287 |
| fear | 0.291 | **0.379** | 0.366 | 0.290 | 0.213 | 0.353 | 0.312 |
| curiosity | 0.002 | −0.012 | −0.012 | **0.042** | 0.002 | −0.016 | −0.015 |
| surprise | 0.012 | −0.003 | −0.004 | **0.013** | −0.011 | NC | −0.003 |
| disgust | **0.194** | 0.116 | 0.028 | 0.097 | 0.042 | 0.070 | 0.061 |
| embarrassment | 0.456 | **0.517** | 0.493 | 0.392 | 0.218 | 0.464 | 0.484 |
| relief | **0.176** | 0.081 | 0.040 | 0.084 | 0.111 | 0.050 | 0.056 |
| excitement | 0.258 | 0.381 | 0.320 | 0.283 | 0.170 | 0.288 | **0.437** |
| amusement | 0.026 | 0.061 | −0.005 | **0.126** | −0.010 | −0.003 | −0.003 |
| gratitude | **0.028** | 0.016 | −0.005 | −0.006 | 0.010 | −0.013 | 0.019 |
| pride | 0.489 | 0.514 | 0.505 | 0.446 | 0.418 | 0.449 | **0.521** |

#### 3.2.2. Comparative performance

Provider-level mean correlations were compared with the fine-tuned RoBERTa emotion classifier. Across the 20 LLMs, the mean correlation exceeded RoBERTa’s for neutral (0.476 vs 0.246) and joy (0.488 vs 0.422) and was equivalent for sadness (0.458 vs 0.457). For anger, the overall LLM mean was lower than RoBERTa (0.259 vs 0.272). RoBERTa exceeded LLM provider mean correlations on 11 of 28 emotions, namely annoyance, realisation, nervousness, grief, approval, caring, admiration, confusion, disgust, relief, and gratitude.

### 3.3. Relationship between depression and sentiment ratings

#### 3.3.1. Expert-rated sentiment correlations

Expert-rated emotions were correlated with expert-rated depression likelihood across all answers. The strongest positive correlations were for disappointment (*r* = 0.502), sadness (*r* = 0.389), annoyance (*r* = 0.266) and nervousness (*r* = 0.262), and the strongest negative correlations were for neutral (r = −0.530), optimism (*r* = −0.496), joy (*r* = −0.442) and approval (*r* = −0.404). After Bonferroni correction across the 28 tests, 21 correlations remained significant (adjusted p < 0.05), including all of those listed (adjusted p < 0.001); amusement, curiosity, desire, grief, realisation, remorse and surprise did not. Correlations among emotions followed the expected structure (S3 Fig).

#### 3.3.2. Predictive value

Exploratory OLS and LASSO regressions examined associations between expert sentiment ratings and expert depression-related scores. The OLS model, relating the expert depression score to all 28 expert sentiment scores (500 answers nested within 50 personae), explained within-dataset variance (*R²* = 0.638, adjusted *R²* = 0.616; *F* = 29.60, *p* < 0.001). After Bonferroni correction across the 28 predictor coefficients, sadness, disappointment and nervousness had significant positive coefficients, and neutral, optimism, joy and pride had significant negative coefficients (adjusted *p* < 0.05). Residuals were mildly non-normal (skew = −0.165, kurtosis = 3.868); the Durbin-Watson statistic was 2.234 and the condition number was 35.0. LASSO retained non-zero coefficients for largely the same predictors (positive: disappointment, nervousness, sadness; negative: neutral, optimism, joy, amusement) and shrank love, surprise and embarrassment to zero (Figure 6).

**Figure 6.**
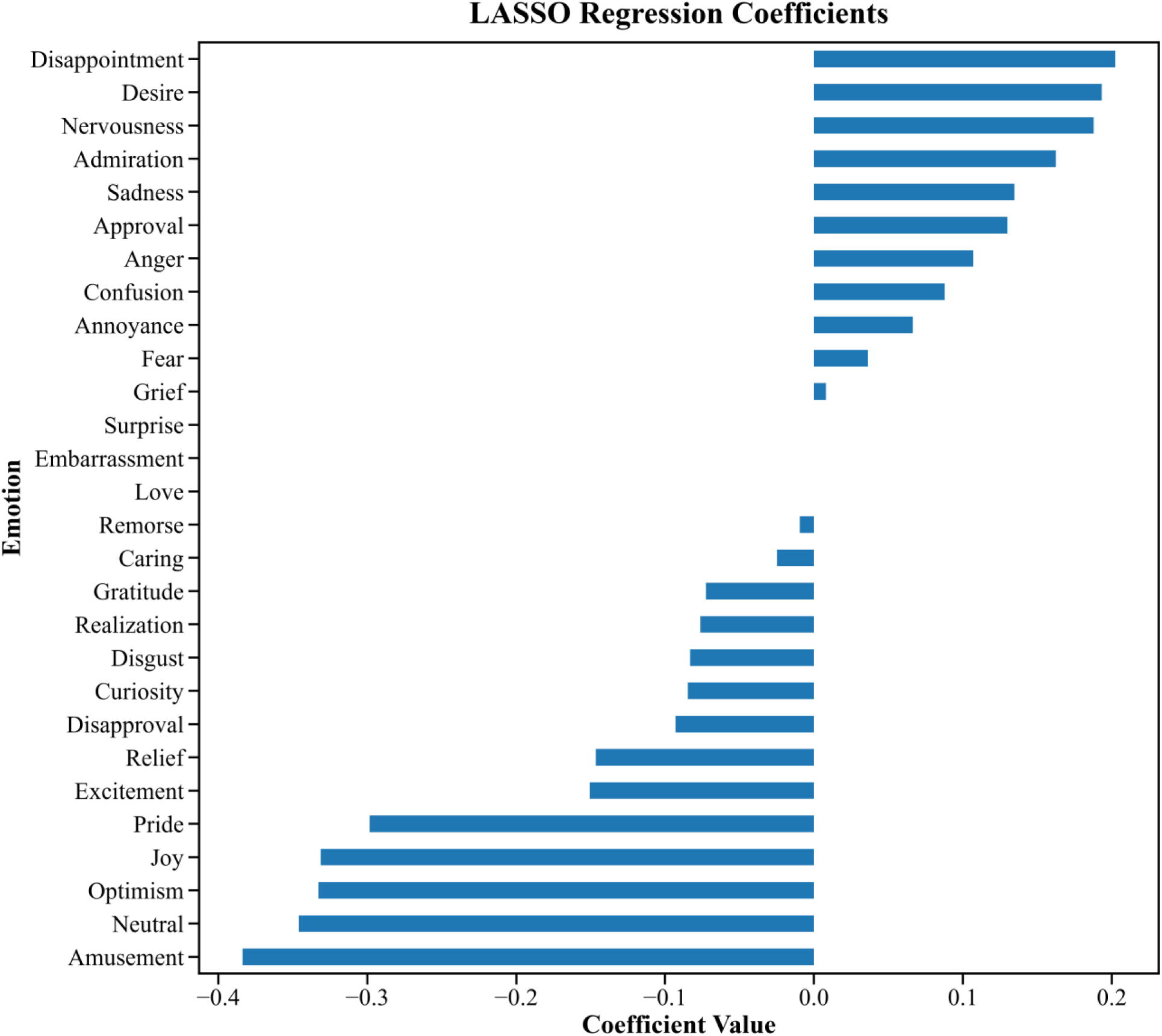
LASSO regression coefficients describing exploratory within-dataset associations between expert sentiment ratings and expert depression-related response scores. *Alt text:* Horizontal bar chart of LASSO coefficients for the 28 emotions, sorted from largest positive to most negative.

## 4. DISCUSSION

The principal finding is that strong association with expert scores and discrimination of expert-defined response categories coexisted with imperfect absolute agreement. Across 20 LLMs, Pearson correlations were 0.883 to 0.905 and AUCs were 0.964 to 0.980, but exact-band agreement averaged 58.16%, despite within-one-band agreement of 92.14%. Upward disagreement was particularly pronounced for intermediate expert ratings. These findings describe performance against expert judgements of 500 answers nested within 50 synthetic personae under controlled conditions.

Reflect-10 prompts concern mood, motivation, relationships, and daily functioning. This potentially concentrates clinically relevant information while retaining the less constrained material examined in social-media studies.[18, 21] This controlled elicitation framework may concentrate depression-related language. Synthetic personae may also express symptoms more explicitly and consistently than real respondents. The reduction in performance reported by Liu et al.[15] when moving from synthetic clinical material to an external dataset provides context for this concern, but does not quantify the generalisation gap for the present benchmark.

Strong overall association also coexisted with meaningful disagreement. Although 92.14% of model assessments were within one band of the expert rating, exact-band agreement was 58.16%, and intermediate responses were often assigned higher bands. This suggests that the LLMs generally recognised the direction of depression-related evidence but were less successful at reproducing the experts’ graded judgement of mixed presentations. In practice, such behaviour could increase sensitivity or referral consequences. Association, discrimination and absolute agreement must be interpreted separately. Mean bias and limits of agreement describe differences from expert ratings; they do not demonstrate calibration of disease probabilities.

The secondary emotion comparison showed substantially more variable associations with expert ratings. RoBERTa had higher correlations than LLM provider means for 11 of 28 emotions, whereas patterns differed for other emotions.

The absence of a clear divide between proprietary and openly available models is also noteworthy. Comparable results across provider groups suggest that useful depression-related language capabilities may be accessible without relying exclusively on the largest commercial systems. For clinical informatics this is relevant because locally hosted open-weight models could avoid transmitting sensitive text to third-party providers. Nevertheless, the small differences between models were descriptive, their confidence intervals overlapped, and superiority was not formally tested. The results therefore support broad capability across the evaluated models.

Exploratory regressions described associations within the expert-rated dataset. Sadness, disappointment and nervousness had positive OLS coefficients, whereas neutral sentiment, optimism, joy and pride had negative coefficients. Together, the emotion ratings explained 63.8% of the variation in depression-related ratings. These patterns are consistent with considering multiple affective features rather than sadness alone, in the context of heterogeneous depressive presentations.[22] However, the associations are not causal, and the shared expert-rating framework may have strengthened the observed relationships.

The evaluation covers models available between October 2024 and January 2026; individual-model rankings are specific to the versions and conditions tested. A reusable synthetic benchmark and pipeline allow subsequent models to be compared with the same expert ratings and the observed disagreement patterns. The Data Availability statement identifies the Supporting Information and pipeline repository; replication depends on their completeness and accessibility and on access to the relevant model versions.

### 4.1. Limitations and future directions

The study used synthetic data only. Fifty psychologist-authored personae enabled controlled comparison without transmitting real patient answers, but may express depression-related characteristics more consistently than real respondents. The generalisation gap for this benchmark is unknown. External-data performance reported by Liu et al.[15] illustrates that performance can fall when models developed on synthetic clinical material are applied to an external dataset. Future research should therefore evaluate Reflect-10 and LLM classification using larger and more diverse samples, including different demographic, cultural and clinical settings.

The 500 responses were derived from the 50 persona clusters, not 500 independent participants. Persona-clustered bootstrap confidence intervals were specified for correlations; however, dependence may affect standard errors, confidence intervals and significance estimates. Future work should apply multilevel or cluster-robust methods throughout and recruit a larger number of independent respondents.

Expert ratings provided a limited reference, not diagnoses established by structured clinical interviews. Further validation should therefore compare LLM assessments with established clinical measures and diagnostic assessment.

The sentiment analysis was affected by the limited occurrence of certain emotions, resulting in near-zero variance and some non-computable correlations. Future studies could use emotion-balanced datasets, compare additional specialist classifiers and formally test differences between model and provider performance. Longitudinal responses may also capture changes in emotional patterns that cannot be observed from individual answers.[21]

Reflect-10 has not been psychometrically validated, and as an instrument targeting early signs, does not include an item on suicidal ideation (DSM-5-TR criterion A9) or on duration and functional impairment. The study used a broad definition of early signs of depression without distinguishing clinical subtypes.

Finally, each model produced a single zero-shot assessment. Hosted LLMs may return different outputs even under nominally deterministic settings. For instance, Atil et al.[24] observed run-to-run variation across five API-hosted models when temperature was set to zero, top-p to one and the random seed was fixed. The analysis supports reproducibility of the subsequent statistical procedures but cannot guarantee identical source responses, particularly since model versions and provider-side inference infrastructure remain outside direct control. Any future clinical investigation would also require appropriate consent, privacy protections, fairness evaluation and clinical oversight, consistent with the ethical principles identified by Martinez-Martin et al.[25].

## 5. CONCLUSION

This study supplies an early-stage, expert-referenced synthetic benchmark of depression-related response scoring across 20 LLMs, with a secondary emotion comparison and exploratory sentiment–depression analyses. Strong association and discrimination coexisted with imperfect absolute agreement, particularly upward disagreement for intermediate expert ratings. The dataset, pipeline, and screening instrument support controlled replication and extension. The study does not validate Reflect-10 for clinical screening or diagnosis, but supports further study. Independent real-respondent, psychometric and diagnostic validation, together with repeated-run evaluation, are future research requirements.

## ACKNOWLEDGEMENTS

The authors thank the following psychologists for providing overall psychological insight, personas, and depression and sentiment ratings used in the experiment: Sadhani Mendis (OzChild, Victoria, Australia); Osada Methmali Munasinghe (Auckland, New Zealand); Dilrukshi Balachandra (Swansea Women’s Aid, United Kingdom); Ashoke Priyadarshana (University of Visual and Performing Arts, Colombo, Sri Lanka); Lasantha Wijesekara (Lady Ridgeway Hospital for Children; Family Health Bureau, Ministry of Health; NIBM, Sri Lanka); and Anne Rebecca Roche (Gateway College Dehiwala, Sri Lanka). Claude (Anthropic) was used to edit the manuscript text and to format it for submission to this journal.

## AUTHOR CONTRIBUTIONS

Conceptualization: OH, BLB. Methodology: OH, BLB. Software: OH. Formal analysis: OH. Data curation: OH. Writing – original draft: OH. Writing – review & editing: OH, BLB. Supervision: BLB.

## DATA AVAILABILITY

The full synthetic dataset (personae, expert ratings, and model outputs) is provided in the Supporting Information. The research pipeline is available at https://github.com/ocean-hettiarachchi/llm-depression-detection-and-sentiment-analysis

## SUPPORTING INFORMATION

**S1 Table.** Abbreviations used in this article.

**S2 Table.** Full set of 50 synthetic personae (P001–P050).

**S3 Table.** Full list of the 28 emotions used for sentiment scoring.

**S4 Table.** Worked examples of expert depression and sentiment probability scores.

**S5 Table.** Full sentiment-analysis performance metrics (correlations and *p*-values) for all 20 models and RoBERTa across all 28 emotions.

**S6 Table.** Full breakdown of the dataset (318,500 data points).

**S1 Appendix.** Verbatim LLM prompts and the research pipeline implementation details, including package versions.

**S1 Fig.** Complete sets of box plots, ROC curves, scatter plots, Bland-Altman plots, graded confusion matrices, per-emotion bar graphs, calibration plots, trend-line graphs, and the dendrogram of expert sentiment profiles for all providers/models.

**S7 Table.** Large language models (LLMs) evaluated using Reflect-10.

| **Model** | **Organisation** |
|---|---|
| Claude 3.5 Haiku | Anthropic |
| Claude 3.5 Sonnet | Anthropic |
| Claude 3.7 Sonnet | Anthropic |
| Claude 3.7 Sonnet Thinking | Anthropic |
| DeepSeek R1 | DeepSeek |
| DeepSeek V3 | DeepSeek |
| DeepSeek V3 0324 | DeepSeek |
| Gemini 2.0 Flash | Google |
| Gemini 2.0 Flash Lite | Google |
| Gemini 2.0 Flash Thinking | Google |
| Gemini 2.5 Pro | Google |
| GPT-4o | OpenAI |
| GPT-4o Mini | OpenAI |
| Llama 3.1 405B | Meta |
| Llama 3.2 3B | Meta |
| Llama 3.3 70B | Meta |
| o1 Mini | OpenAI |
| o3 Mini | OpenAI |
| Qwen 2.5 72B | Alibaba |
| Qwen QwQ 32B | Alibaba |

**S2 Fig.**
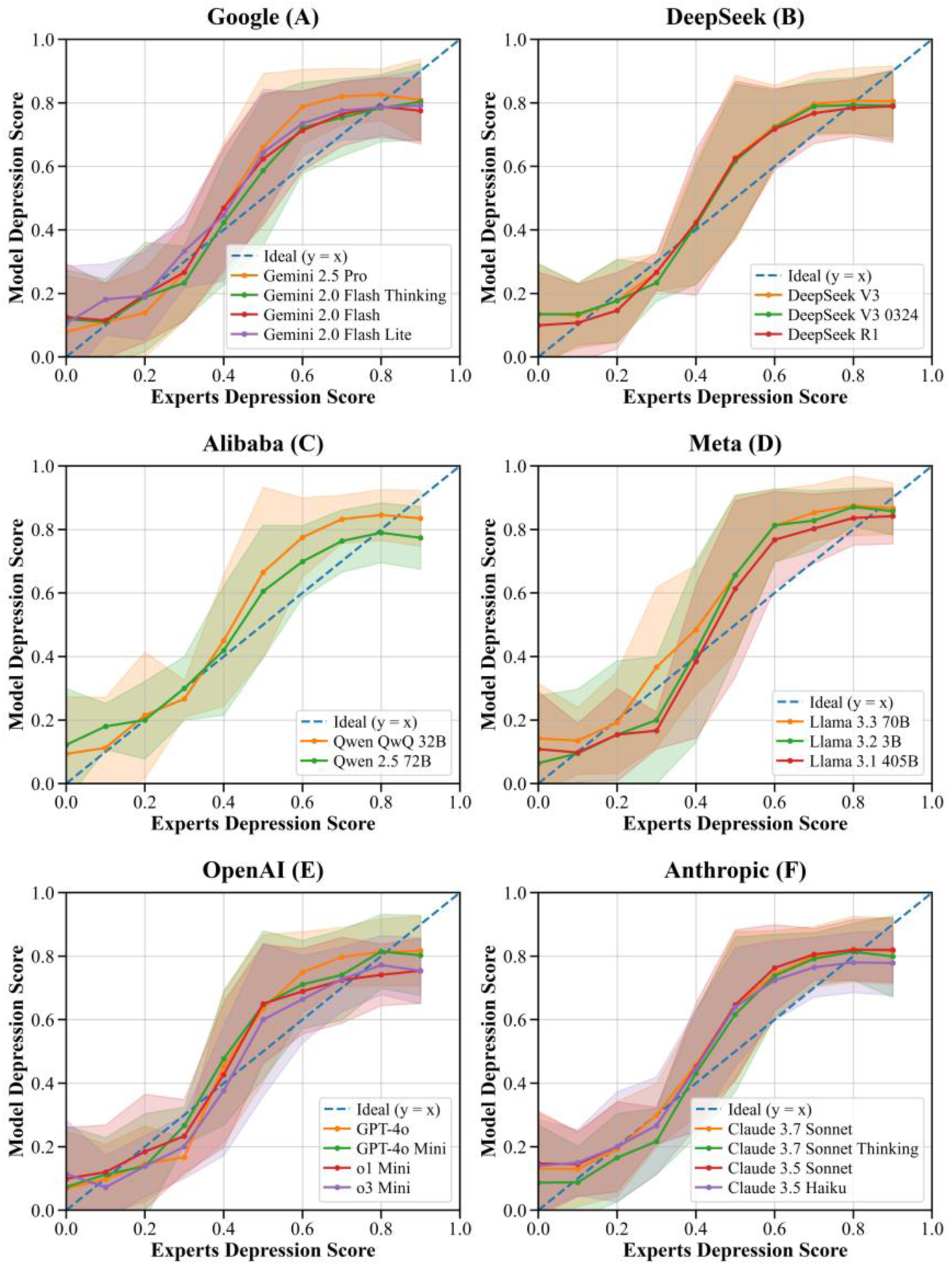
Uncertainty-band (mean ± SD) line plots of model vs. expert depression scores.

**S3 Fig.**
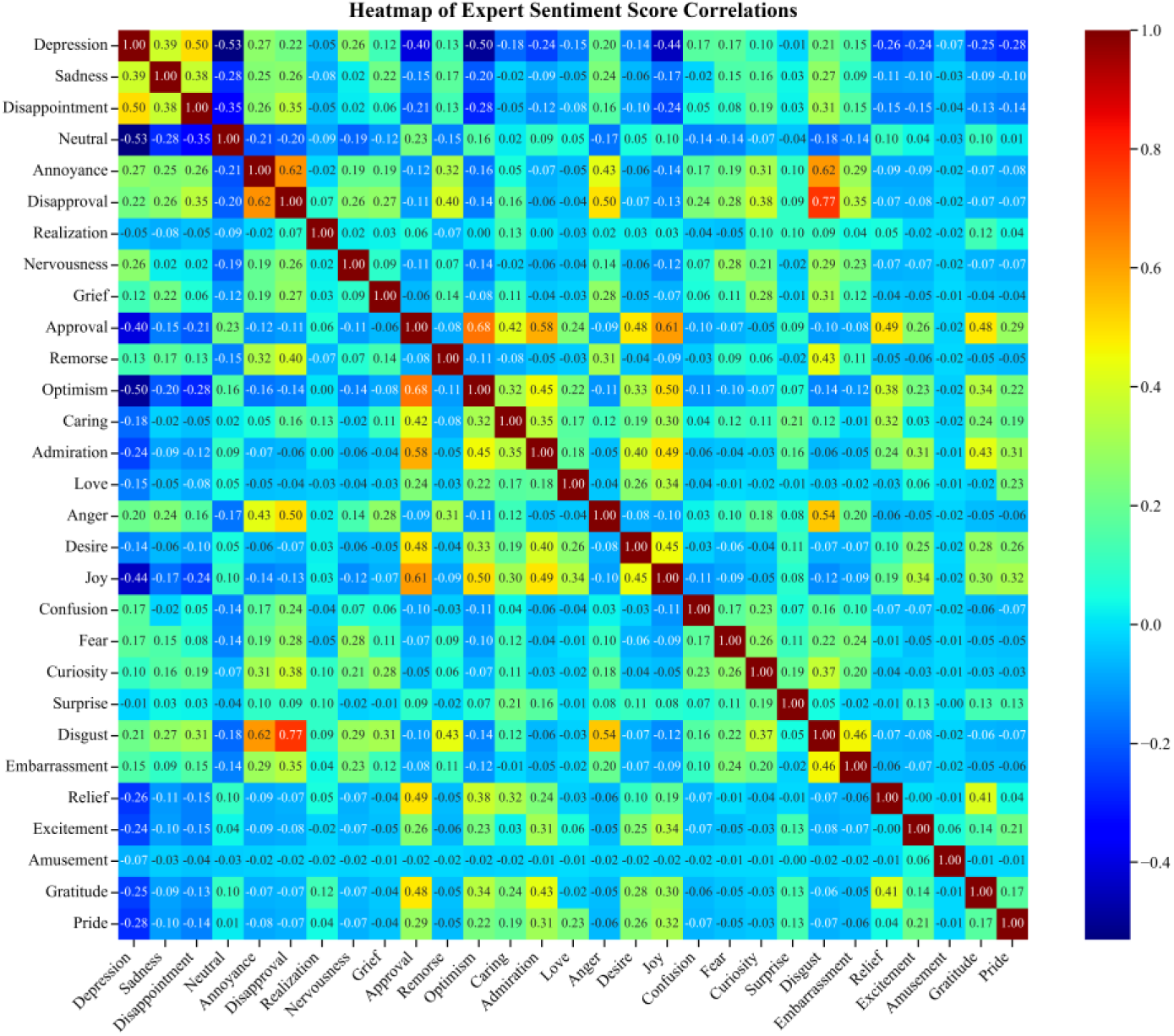
Heatmap of correlations among expert-rated emotions and depression likelihood.

